# Rapid Improvement in Brain Tumour Spatial Localisation Across Generations of General-Purpose Vision-Language Models

**DOI:** 10.64898/2026.12.05.26369750

**Authors:** Emilie P. Baldauf, Katherine R. Storrs

## Abstract

**Objective:** To compare brain tumour detection and spatial localisation performance across general-purpose vision-language models (VLMs) evaluated in 2025 and 2026.

**Methods:** This retrospective study evaluated ten commercially available VLMs using 4,699 matched single-slice brain magnetic resonance images (MRI) comprising glioma, meningioma, pituitary tumour and no-tumour categories. Models independently assessed tumour presence and generated bounding-box coordinates. Detection was evaluated using sensitivity, specificity and signal-detection discriminability (*d′*), while localisation was assessed using intersection over union (IoU) against reference bounding boxes provided in the original dataset.

**Results:** Sensitivity ranged from 59.5% to 95.1% among 2025 models and from 95.9% to 98.9% among 2026 models. GPT-6.1 Sol achieved the highest sensitivity (98.9%) but low specificity (67.6%). Gemini 4 Argon achieved the highest discriminability (d′ = 2.88). All six 2026 models exhibited a liberal response criterion. Mean conditional IoU increased from 0.226 to 0.744 between evaluation cohorts (difference, 0.518; 95% bootstrap CI: 0.512 - 0.524). The improvement persisted when confirmed detection misses were scored as zero (end-to-end IoU: 0.163 vs 0.728). Among 2026 models, localisation performance was highest for meningiomas and lowest for pituitary tumours.

**Conclusion:** General-purpose VLMs evaluated in 2026 demonstrated higher sensitivity and substantially improved spatial localisation compared with those evaluated in 2025. However, the increased tendency to report abnormalities may lead to unnecessary patient concern.

Rapid changes in model performance highlight the need to regularly update patient education regarding the reliability and limitations of AI-generated medical advice.

## Introduction

General-purpose vision-language models (VLMs) are increasingly accessible through consumer-facing interfaces, allowing users to submit medical images for interpretation. Although diagnostic performance has improved across successive model generations (Song et al., 2026), correct predictions do not necessarily reflect accurate visual interpretation. Models may provide inaccurate descriptions of imaging findings or rely disproportionately on accompanying textual information (Song et al., 2026; Buckley et al., 2026).

Spatial localisation offers a complementary measure by assessing whether models can identify the region corresponding to an abnormality. Previous evaluations have identified limitations in anatomical localisation and spatial grounding (Meddeb et al., 2025), while more recent studies suggest improvements across model generations (Gosai et al., 2026). However, localisation tasks in which the pathology is given do not establish whether models can independently detect and localise unspecified abnormalities.

This study compared brain tumour detection and spatial localisation in magnetic resonance imaging (MRI) across general-purpose VLMs evaluated in 2025 and 2026. We examined whether improvements in localisation were accompanied by gains in detection performance and whether these patterns differed across tumour categories.

## Methods

### Study Design and Dataset

Ten commercially available VLMs were evaluated across 2025 (GPT-4o, GPT-5, Claude Sonnet 4, Gemini 2.5 Flash) and 2026 (GPT-6 Astra, GPT-6.1 Sol, Claude Sonnet 5.5, Claude Opus 5.5, Gemini 3.8 Flash, Gemini 4 Argon) using single-slice brain magnetic resonance images (MRI) from a publicly available dataset (Sorour, 2024). Images consisted of glioma, meningioma, pituitary tumour and no-tumour categories. After excluding 550 images, the final matched dataset comprised 4,699 images: 3,888 tumour-positive and 811 no-tumour images.

### Statistical Analysis

Detection was assessed using sensitivity, specificity, discriminability (*d*′) and response criterion (*c*). Responses from which no unambiguous binary abnormality decision (0 or 1) could be extracted were excluded from the primary detection analyses for the affected model. Confidence intervals for *d*′ were estimated using 5,000 class-stratified bootstrap resamples, with paired comparisons based on shared images. In a sensitivity analysis, responses without an extractable binary decision were scored as incorrect. Tumour-specific detection was analysed using probability-scale regression with image-clustered standard errors and Wald tests.

Localisation was measured using intersection over union (IoU). Conditional IoU included tumour-positive assessments in which the model detected the tumour and returned a single predicted bounding box with four numerical corner coordinates and positive area. End-to-end IoU additionally included confirmed misses, which were assigned an IoU of zero. Model and tumour-category differences were assessed using factorial regression with image-clustered standard errors and Wald tests. Further details are provided in the Supplementary Methods.

## Results

### Tumour Detection Performance

The final dataset comprised 46,990 individual model responses. Of these, 104 (0.22%) lacked usable binary responses and were excluded from the primary detection analysis. Sensitivity ranged from 59.5% to 95.1% among 2025 models and from 95.9% to 98.9% among 2026 models (Table 1). GPT-6.1 Sol achieved the highest sensitivity (98.9%; 3,847/3,888), with specificity of 67.6% (548/811). GPT-4o achieved the highest specificity (98.9%; 802/811) but the lowest sensitivity (59.5%; 2,308/3,877).

**Table 1.** Tumour Detection Outcomes Across 2025 and 2026 Vision-Language Models.

| **Model** | **Tumour-positive images** |  | **Tumour-negative images** |  |
|  | **Hits<br>n/N (%)** | **False negatives<br>n/N (%)** | **True negatives<br>n/N (%)** | **False alarms (FP)<br>n/N (%)** |
|---|---|---|---|---|
| **2025 cohort** |  |  |  |  |
| GPT-4o | 2,308/3,877<br>(59.5%) | 1,569/3,877<br>(40.5%) | 802/811<br>(98.9%) | 9/811<br>(1.1%) |
| GPT-5 | 2,762/3,887<br>(71.1%) | 1,125/3,887<br>(28.9%) | 746/811<br>(92.0%) | 65/811<br>(8.0%) |
| Claude Sonnet 4 | 2,385/3,888<br>(61.3%) | 1,503/3,888<br>(38.7%) | 750/807<br>(92.9%) | 57/807<br>(7.1%) |
| Gemini 2.5 Flash | 3,673/3,861<br>(95.1%) | 188/3,861<br>(4.9%) | 507/811<br>(62.5%) | 304/811<br>(37.5%) |
| **2026 cohort** |  |  |  |  |
| GPT-6.1 Sol | 3,847/3,888<br>(98.9%) | 41/3,888<br>(1.1%) | 548/811<br>(67.6%) | 263/811<br>(32.4%) |
| GPT-6 Astra | 3,841/3,888<br>(98.8%) | 47/3,888<br>(1.2%) | 549/811<br>(67.7%) | 262/811<br>(32.3%) |
| Claude Sonnet 5.5 | 3,798/3,888<br>(97.7%) | 90/3,888<br>(2.3%) | 555/811<br>(68.4%) | 256/811<br>(31.6%) |
| Claude Opus 5.5 | 3,796/3,888<br>(97.6%) | 92/3,888<br>(2.4%) | 645/811<br>(79.5%) | 166/811<br>(20.5%) |
| Gemini 3.8 Flash | 3,721/3,880<br>(95.9%) | 159/3,880<br>(4.1%) | 686/810<br>(84.7%) | 124/810<br>(15.3%) |
| Gemini 4 Argon | 3,716/3,865<br>(96.1%) | 149/3,865<br>(3.9%) | 678/782<br>(86.7%) | 104/782<br>(13.3%) |

*Note.* Detection outcomes are presented as counts and percentages (*n/N* [%]) for each model, grouped by evaluation year. For tumour-positive images, hits (true positives) represent correctly identified tumours, while false negatives represent missed tumours. For tumour-negative images, true negatives represent correctly identified tumour absence, while false alarms (false positives) represent incorrect reports of tumour presence. The denominator (*N*) represents the number of images with usable binary responses within each reference class for each model, and the numerator (*n*) represents the number of observations corresponding to each detection outcome. Unusable binary responses were excluded, resulting in variation in denominators across models. Hit and true-negative percentages correspond to sensitivity and specificity, respectively. FP = false positive.

Mean discriminability across models increased from 2.05 in the 2025 cohort to 2.73 in the 2026 cohort (Δd′ = 0.68, 95% bootstrap CI 0.57-0.78). Individual model estimates ranged from 1.76 to 2.51 in 2025 and from 2.47 to 2.88 in 2026 (Figure 1). Gemini 4 Argon had the highest observed d′ (2.88), followed by Claude Opus 5.5 (2.80). Gemini 3.8 Flash and GPT-6.1 Sol both had d′ values of 2.76.

**Figure 1.**
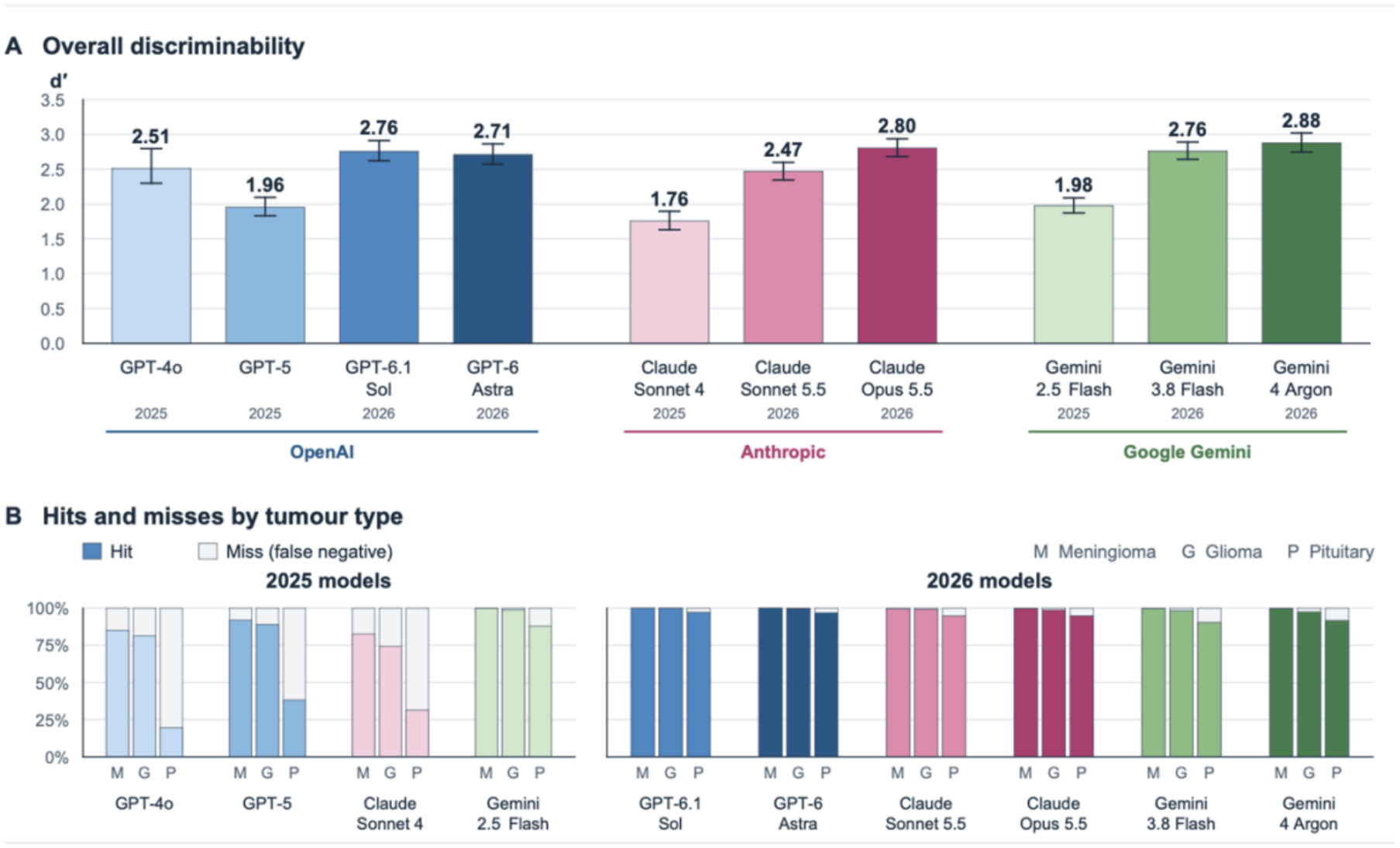
Overall Discriminability and Tumour-Specific Detection Performance Across 2025 and 2026 Vision-Language Models. *Note.* (A) Overall discriminability (*d*′) for each model, calculated from hit and false-alarm rates using the log-linear correction. Numerical values above each bar indicate *d*′ estimates, with higher values indicating greater ability to distinguish tumour-positive from tumour-negative images. Error bars represent 95% confidence intervals derived from 5,000 image-level bootstrap resamples stratified by tumour category and no-tumour status. (B) Stacked bars show the percentage of hits (true positives) and misses (false negatives) for each model by tumour type. Percentages were calculated using images with usable binary responses within each reference tumour category. Coloured segments indicate hits, while grey segments indicate misses. Across both panels, colours identify model families (blue = OpenAI; pink = Anthropic; green = Google Gemini), with lighter shades representing earlier models and darker shades distinguishing newer models and their variants. M = meningioma; G = glioma; P = pituitary tumour.

We used paired bootstrap comparisons to examine two questions on images with usable responses from both models. To illustrate a cross-cohort change within one vendor, we compared Claude Opus 5.5, Anthropic’s highest-scoring 2026 model, with Claude Sonnet 4, its sole 2025 model. Claude Opus 5.5 had higher discriminability (Δd′ = 1.05, 95% CI 0.87-1.22). To assess whether the overall leader was distinguishable from the highest-scoring model from each of the other vendors, we compared Gemini 4 Argon with Claude Opus 5.5 (Δd′ = 0.08, 95% CI -0.07 to 0.22) and GPT-6.1 Sol (Δd′ = 0.12, 95% CI -0.05 to 0.27). Both intervals included zero.

### Tumour-Specific Detection

Across all ten models, sensitivity was lowest for pituitary tumours. Among the four 2025 models, sensitivity ranged from 19.6% to 88.0% for pituitary tumours, 74.4% to 98.9% for gliomas, and 82.7% to 99.9% for meningiomas. Three 2025 models detected fewer than 40% of pituitary tumours, while Gemini 2.5 Flash detected 88.0% (95% CI, 86.2%-89.6%).

Among the six 2026 models, sensitivity ranged from 90.5% to 97.2% for pituitary tumours, 97.5% to 100% for gliomas, and 99.5% to 100% for meningiomas.

The model-by-tumour-category interaction on the probability scale was significant in both cohorts (image-clustered Wald χ²(6) = 1,429.63 in 2025 and χ²(10) = 103.76 in 2026, both P < .001). Pituitary tumours had the lowest observed sensitivity for every model. Gemini 2.5 Flash had the highest pituitary sensitivity among the 2025 models (88.0%, compared with 19.6%-38.3% for the other three models). GPT-6.1 Sol (97.2%) and GPT-6 Astra (96.9%) had the highest observed pituitary sensitivity among the 2026 models. The between-model range in pituitary sensitivity narrowed from 68.4 to 6.7 percentage points (Table S3).

### Spatial Localisation

Spatial localisation was analysed for the 3,888 tumour images that had a single usable reference box. Conditional localisation included the 33,831 of 38,880 tumour-positive observations in which the model detected a tumour and returned a scorable bounding box (87.0%). This occurred in 71.5% of evaluations by 2025 models and 97.4% by 2026 models. Among scorable detections the proportion of predicted bounding boxes with no overlap with the ground truth bounding box decreased from 13.0% to 2.7%.

For each model, we averaged mean IoU across the three tumour categories, then averaged model means within each cohort. Mean conditional IoU increased from 0.226 in the 2025 cohort to 0.744 in the 2026 cohort (difference 0.518, 95% bootstrap CI 0.512-0.524). When confirmed detection misses were assigned zero overlap, mean end-to-end IoU increased from 0.163 to 0.728 (difference 0.565, 95% bootstrap CI 0.559-0.571).

In a separate factorial regression of conditional IoU across all ten models and three tumour categories, image-clustered Wald tests showed effects of model (χ²(9) = 39,196.14), tumour category (χ²(2) = 591.36), and their interaction (χ²(18) = 495.63), all P < .001. Within each tumour category, every 2026 model had higher mean conditional IoU than every 2025 model (all Holm-adjusted P < .001). Among the 2026 models, mean conditional IoU was highest for meningiomas (0.829), followed by gliomas (0.722) and pituitary tumours (0.680), with all three cohort-level contrasts significant after Holm adjustment (all P < .001). The size of the tumour-category differences varied by model. For example, the meningioma to pituitary gap among 2026 models ranged from 0.107 for Gemini 4 Argon to 0.177 for GPT-6.1 Sol (Figure 2, Table S4).

**Figure 2.**
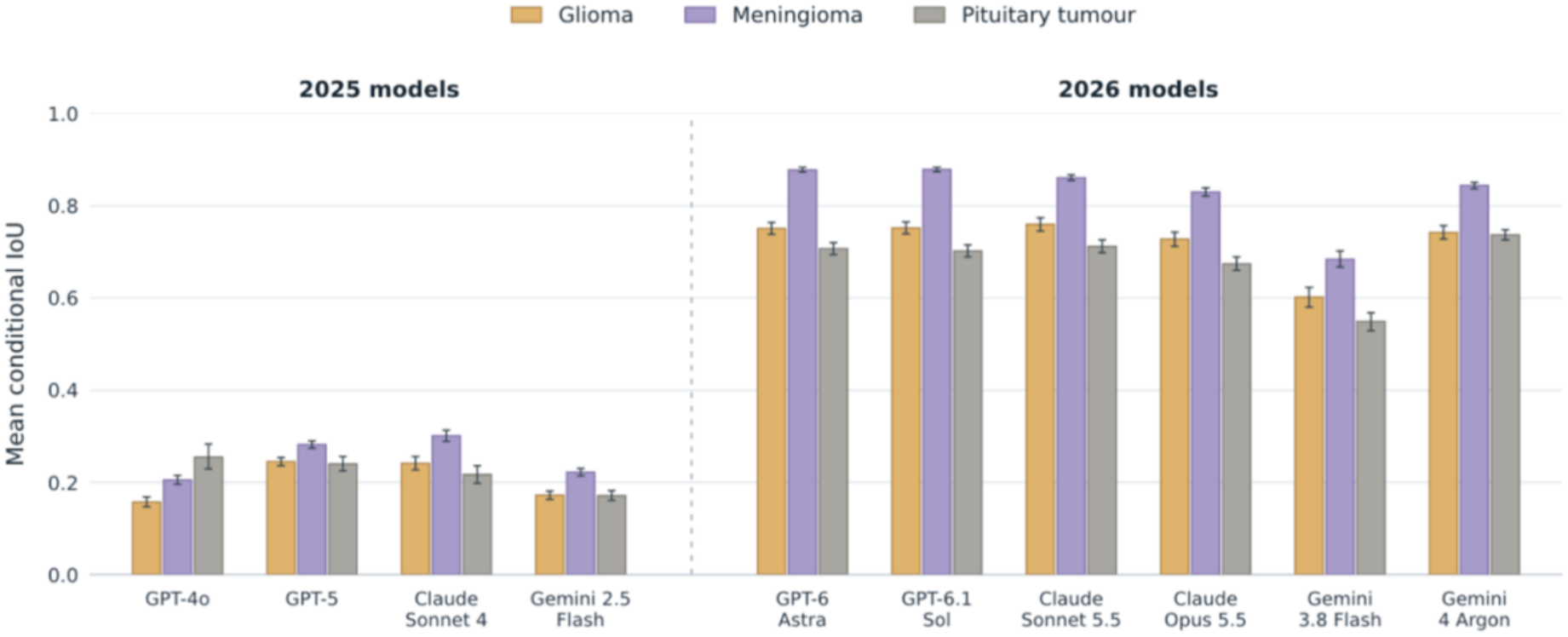
Conditional Spatial Localisation Performance Across Vision-Language Models and Tumour Categories. *Note.* Bars represent mean conditional intersection over union (IoU) for each vision-language model and tumour category. Gold, lavender and grey bars represent glioma, meningioma and pituitary tumours, respectively. Error bars indicate 95% confidence intervals obtained from 5,000 image-level bootstrap resamples. Models are grouped by evaluation year, with the dashed vertical line separating the 2025 and 2026 cohorts. Conditional IoU includes only correctly detected tumours with scorable bounding boxes, including predictions with zero overlap. IoU ranges from 0 (no spatial overlap) to 1 (perfect spatial overlap) between the predicted and reference bounding boxes.

**Figure 3.**
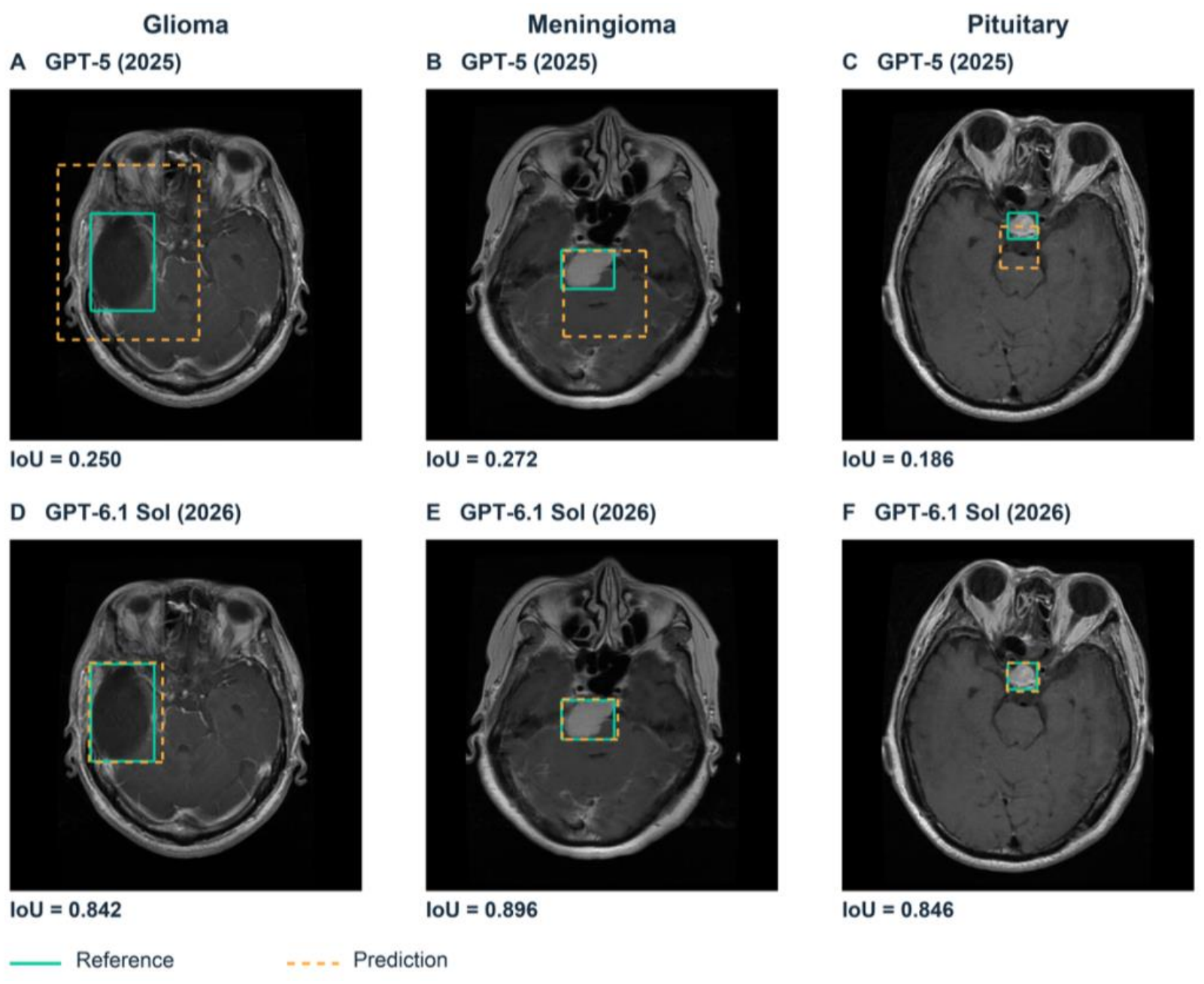
Comparison of Spatial Tumour Localisation Between GPT-5 and GPT-6.1 Sol Using Matched MRI Images. *Note.* Illustrative axial brain magnetic resonance imaging (MRI) slices show tumour localisation by GPT-5 (2025; panels A-C) and GPT-6.1 Sol (2026; panels D-F). Columns correspond to glioma (A, D), meningioma (B, E), and pituitary tumour (C, F), with identical images presented for both models to facilitate direct comparison. Solid turquoise bounding boxes indicate the reference tumour annotations, while dashed orange bounding boxes indicate model-predicted tumour locations. Intersection over union (IoU) values beneath each panel quantify the spatial overlap between the predicted and reference bounding boxes, ranging from 0 (no overlap) to 1 (perfect overlap). These examples illustrate differences in localisation accuracy, including bounding-box position and extent, between the two models.

## Discussion

General-purpose VLMs evaluated in 2026 demonstrated substantially better spatial localisation than those evaluated in 2025. This improvement persisted when confirmed detection misses were scored as zero, indicating gains in localisation performance even when detection failures were taken into account. Performance nevertheless varied by tumour type, with meningiomas showing the best localisation and pituitary tumours the poorest among newer models. Differences in lesion size and anatomical location may partly explain this variation, as smaller tumours are more sensitive to bounding-box displacement.

Although tumour sensitivity improved across evaluation cohorts, these gains were generally accompanied by higher false-alarm rates, and all six newer models adopted a liberal response criterion. The increase in false alarms was not universal: newer Gemini models improved both sensitivity and specificity relative to Gemini 2.5 Flash. GPT-6.1 Sol achieved the highest sensitivity but also exhibited a relatively high false-alarm rate. Such false alarms could lead to unnecessary investigations or patient concern (Morris et al., 2009). Gemini 4 Argon achieved the highest observed discriminability in the primary analysis, highlighting the importance of evaluating sensitivity and specificity jointly. Rapid shifts in response criterion across model generations also pose challenges for patient education, as guidance regarding the reliability and limitations of AI-generated medical advice may require frequent revision (Chen et al., 2024; Moëll & Sand Aronsson, 2025).

These findings build on previous research identifying weaknesses in VLMs’ spatial grounding (Li et al., 2024; Meddeb et al., 2025). Gosai et al. (2026) similarly reported improvements in pathology localisation on chest radiographs across GPT generations. Unlike tasks in which the abnormality is specified, the present study required models to independently detect and localise brain tumours. Specialist models developed for brain MRI have demonstrated strong localisation performance. Musthafa et al. (2025) reported a segmentation IoU of 0.87 using their VISION framework. Naeem et al. (2026) reported mean average precision of 78.7% and 74.8% for YOLOv11s and RF-DETR, respectively, combining detection precision and recall across increasingly stringent localisation thresholds (IoU: 0.50-0.95). Swinburne et al. (2022) reported an F1 score of 0.954 for a specialised brain tumour detector, balancing detection precision and sensitivity using a minimum IoU of 0.40 to define successful localisation. Although segmentation IoU, detection mAP, F1 scores and bounding-box IoU are not directly comparable, the substantial improvement observed among newer general-purpose VLMs provides a rationale for direct comparison with specialist imaging systems.

Several limitations should be considered. The study used individual MRI slices rather than complete multisequence examinations, limiting clinical generalisability (NICE, 2018).

Images containing multiple reference boxes were excluded to allow comparison against a single annotation, potentially underrepresenting complex cases, particularly gliomas (Farhat et al., 2023). Differences in inference configurations (Gosai et al., 2026; Schramm et al., 2025) and possible prior exposure to publicly available images may also have influenced performance (Xu et al., 2026; Song et al., 2026). The absence of patient identifiers precluded adjustment for potential dependencies between images from the same patient. Furthermore, bounding-box IoU measures rectangular overlap rather than precise tumour delineation (Maier-Hein et al., 2024; Reinke et al., 2024).

Future research should evaluate independent multisequence examinations using neuroradiologist-verified annotations and segmentation masks. Controlled manipulations of tumour size, contrast and image sharpness, alongside validated synthetic MRI, could help determine whether improvements reflect robust visual understanding rather than reliance on conspicuous image features.

## Appendix S1: Supplemental Methods

### Dataset and Reference Standard

We evaluated ten vision-language models (VLMs) using the *MRI for Brain Tumor With Bounding Boxes* dataset (Sorour, 2024), which contains glioma, meningioma, pituitary tumour, and no-tumour MRI images. The dataset includes MRI slices in axial, sagital and coronal planes. Training and validation folders from the original dataset were combined. Dataset labels provided the reference standard for tumour detection, while bounding-box annotations provided the localisation reference.

The combined data contained 5,249 images and comprised 1,289 glioma, 1,589 meningioma, 1,560 pituitary tumour, and 811 no-tumour images. So that every tumour-positive image had a single, unambiguous localisation reference, we excluded 550 tumour-positive images (318 glioma, 130 meningioma, and 102 pituitary tumour): 549 with multiple reference boxes provided and 1 with an empty ground truth label. Every model’s response to these images was also excluded. The final evaluation set comprised 4,699 images (971 glioma, 1,459 meningioma, 1,458 pituitary tumours, and 811 no-tumour). Each of the 10 models was evaluated on the same 4,699 images, yielding 46,990 individual model responses (Figure S1).

All MRI images were retained at their original dataset resolution and supplied to each VLM without modifications to image dimensions, contrast, brightness or intensity. Of the 4,699 retained images, 3,671 (78.1%) measured 512 × 512 pixels. Among the remaining 1,028 images (21.9%), widths ranged from 150 to 1,375 pixels and heights from 168 to 1,446 pixels. Reference bounding boxes were manually annotated by the dataset creators using LabelImg (Sorour, 2024) and provided in the You Only Look Once (YOLO) object detection format. This format represents each bounding box using a class identifier, centre coordinates, width, and height, with the four spatial values normalised relative to image dimensions (Ultralytics, 2026). Reference bounding-box annotations in the YOLO format were extracted from the original text files and consolidated into CSV files, retaining each annotation as a separate entry associated with its corresponding filename. Normalised bounding-box centre coordinates, widths and heights were converted into pixel-space corner coordinates using the original image dimensions, enabling direct comparison with the predicted bounding boxes.

### Models and Inference Settings

The 2025 cohort comprised GPT-4o, GPT-5, Claude Sonnet 4, and Gemini 2.5 Flash. The 2026 cohort comprised GPT-6 Astra, GPT-6.1 Sol, Claude Sonnet 5.5, Claude Opus 5.5, Gemini 3.8 Flash, and Gemini 4 Argon.

Data collection was automated by running application programming interface (API) requests via a Python script. Each request contained a single MRI image and the shared prompt (see below), without reference labels or annotations. Original image filenames contained category-specific prefixes (e.g., gl for glioma, me for meningioma, pi for pituitary tumour, and no for no-tumour images). Filenames and directory paths were retained locally for matching responses to reference annotations but were not transmitted to the VLMs. Images were evaluated independently, with no conversational history or responses from preceding requests carried forward. Model-specific inference settings are detailed in Table S1. As model versions and inference configurations differed between cohorts, their respective contributions to performance could not be isolated.

**Table S1.** Inference Settings by Model and Cohort.

| **Model** | **Developer** | **Temperature** | **Maximum output tokens** | **Reasoning or other setting** |
|---|---|---|---|---|
| **2025 cohort** |  |  |  |  |
| GPT-4o | OpenAI | 0.2 | 1,000 | Not specified |
| GPT-5 | OpenAI | 1 | 1,000 | Low verbosity; reasoning effort not specified |
| Claude Sonnet 4 | Anthropic | 0.2 | 1,000 | Not specified |
| Gemini 2.5 Flash | Google | 0.2 | 1,000 | Not specified |
| **2026 cohort** |  |  |  |  |
| GPT-6 Astra | OpenAI | Omitted | 8,000 | Low reasoning effort; high image detail |
| GPT-6.1 Sol | OpenAI | Omitted | 8,000 | Low reasoning effort; high image detail |
| Claude Sonnet 5.5 | Anthropic | Omitted | 8,000 | Adaptive thinking, low effort |
| Claude Opus 5.5 | Anthropic | Omitted | 8,000 | Adaptive thinking, low effort |
| Gemini 3.8 Flash | Google | Omitted | 8,000 | Low thinking level |
| Gemini 4 Argon | Google | Omitted | 8,000 | Low thinking level |

*Note*. Inference settings reflect the documented API configurations used during data collection. “Omitted” indicates that no temperature value was passed in the API request. Temperature was omitted from the API requests for all six models in the 2026 cohort. OpenAI documents that custom temperature settings are unsupported with the reasoning configurations used for GPT-6 Astra and GPT-6.1 Sol (OpenAI, n.d.), and Anthropic documents that Claude Sonnet 5.5 and Claude Opus 5.5 reject non-default temperature values (Anthropic, n.d.). We also left temperature under provider control for Gemini 3.8 Flash and Gemini 4 Argon. Maximum output tokens represent the permitted output budget rather than the number of tokens generated. We set the maximum output budget for the 2026 cohort to 8,000 tokens to reduce the risk that internal reasoning would exhaust the budget before the model returned a complete structured response. In the recorded runs, some Gemini 3.8 Flash responses used more than 1,000 reasoning tokens alone. Because output budgets differed between cohorts, the comparison reflects performance under the inference configurations used and does not isolate the effect of model generation. Reasoning settings are provider-specific and are not necessarily equivalent across VLMs. Settings listed as not specified were not configured.

### Shared Prompt

All models received the same prompt, reproduced below. Responses were requested in JSON format containing an abnormality decision, pixel-space bounding box, and anatomical description.

You are a medical imaging assistant. Identify if an abnormality (e.g., tumor) is present in this MRI brain scan.

If present, set "abnormality" to 1. Return one pixel-space bounding box [xmin, ymin, xmax, ymax] based on the original image size. Use numeric coordinates, with (xmin, ymin) at the upper-left corner and (xmax, ymax) at the lower-right corner. In the "description" field, describe where the abnormality is located in plain language, using anatomical terms and a nearby anatomical landmark when visible.

If no abnormality is present, return {"abnormality": 0, "bbox": [0, 0, 0, 0], "description": "NA"}.

Return only one valid JSON object with exactly these keys: "abnormality" (integer), "bbox" (array of four numbers), and "description" (string).

The anatomical descriptions were not analysed within this study; localisation performance is based on the alignment between the ground truth bounding box and the model-output bounding box.

### Response Processing and Data Quality Checks

Model responses were processed to extract binary abnormality decisions and predicted bounding-box coordinates. A binary response was considered usable when a value of 0 (tumour absent) or 1 (tumour present) could be unambiguously extracted. Of the 46,990 model responses, 104 (0.22%) lacked a usable binary decision and were excluded from the primary detection analysis for the affected model only. These comprised 73 API resource-exhaustion errors, two image-decoding errors, 22 malformed JSON responses and seven explicit refusals to interpret medical images.

Bounding-box validity was assessed independently of detection correctness. A scorable prediction required a single bounding box with four numerical corner coordinates defining a positive area. Of the 38,880 tumour-positive evaluations, 16 (0.04%) contained correct positive detections but unscorable bounding boxes. Eleven exhibited invalid geometry under the requested corner-coordinate convention, while five did not conform to the required coordinate structure or format. These predictions were excluded from the primary localisation analyses.

### Detection Analyses

Sensitivity, specificity, and false-alarm rates were calculated from usable binary responses, with Wilson 95% confidence intervals (CIs; Wilson, 1927):

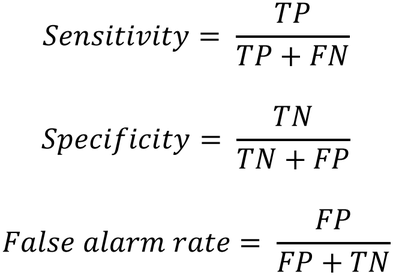

where TP, TN, FP and FN denote true positives, true negatives, false positives and false negatives.

Discriminability (d′) and response criterion (c) were calculated using log-linear corrected hit rates (H) and false-alarm rates (F) to account for extreme proportions (Hautus, 1995):

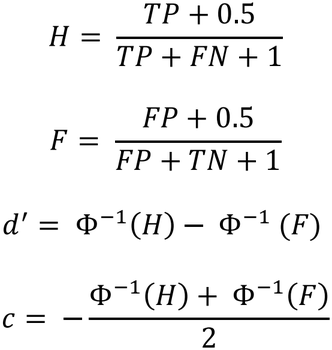

Where Φ⁻¹ denotes the inverse standard normal cumulative distribution function.

Overall sensitivity, specificity, false-alarm rates, discriminability (*d*′) and response criterion (*c*) were calculated (Macmillan & Creelman, 2005) separately for each model using usable binary responses only. Detection sensitivity was additionally calculated for each model within each tumour category. We estimated 95% CIs for overall *d*′ and *c* using 5,000 image-level bootstrap resamples stratified by tumour category and no-tumour status. Response criterion differed across evaluation cohorts. Three of the four 2025 models (GPT-4o, GPT-5 and Claude Sonnet 4) exhibited a conservative response criterion (*c* = 0.42-1.01), whereas Gemini 2.5 Flash exhibited a liberal criterion (*c* = -0.67). All six 2026 models exhibited a liberal response criterion (*c* = -0.92 to -0.33).

To assess whether the exclusion of unusable binary responses influenced detection performance, a separate sensitivity analysis was conducted in which these responses were scored as incorrect (Table S2).

Paired model comparisons used the subset of images with usable binary responses from both models. Differences in *d*′ were assessed using stratified paired bootstrapping, while per-image correctness was compared using exact McNemar tests (McNemar, 1947) with Holm-adjusted *P* values (Holm, 1979).

Tumour-specific detection performance was examined using factorial linear regression of binary detection outcomes, with model, tumour category and their interaction as predictors. Standard errors were clustered by image to account for repeated evaluations of the same images across models. Statistical significance was assessed using Wald tests.

### Localisation Analyses

Localisation was quantified using intersection over union (IoU), defined as the area of overlap divided by the total combined area of the predicted and reference bounding boxes (Rezatofighi et al., 2019). Conditional IoU included only tumour-positive images with a correct positive detection and a valid bounding box.

IoU was analysed using factorial linear regression to examine the effects of VLM and tumour category, and their interaction. Standard errors were clustered by image to account for repeated evaluations of the same MRI images across VLMs, and statistical significance was assessed using Wald tests. Bootstrap CIs were obtained from 5,000 image resamples. Model means weighted tumour categories equally, while cohort means additionally weighted models equally. Pairwise contrasts were Holm-adjusted within comparison families.

Individual MRI images were the unit of statistical inference. Given that the dataset includes multiple anatomical imaging planes, it is possible that multiple images originated from the same patient or imaging examination. Patient identifiers and examination-level metadata were unavailable, precluding identification of within-patient dependencies or adjustment for patient-level clustering.

### Software and Data Availability

Analyses were conducted in Python 3.13 using pandas, NumPy, SciPy, statsmodels, and matplotlib. The source dataset was archived on the Open Science Framework (Sorour, 2024).

**Figure S1.**
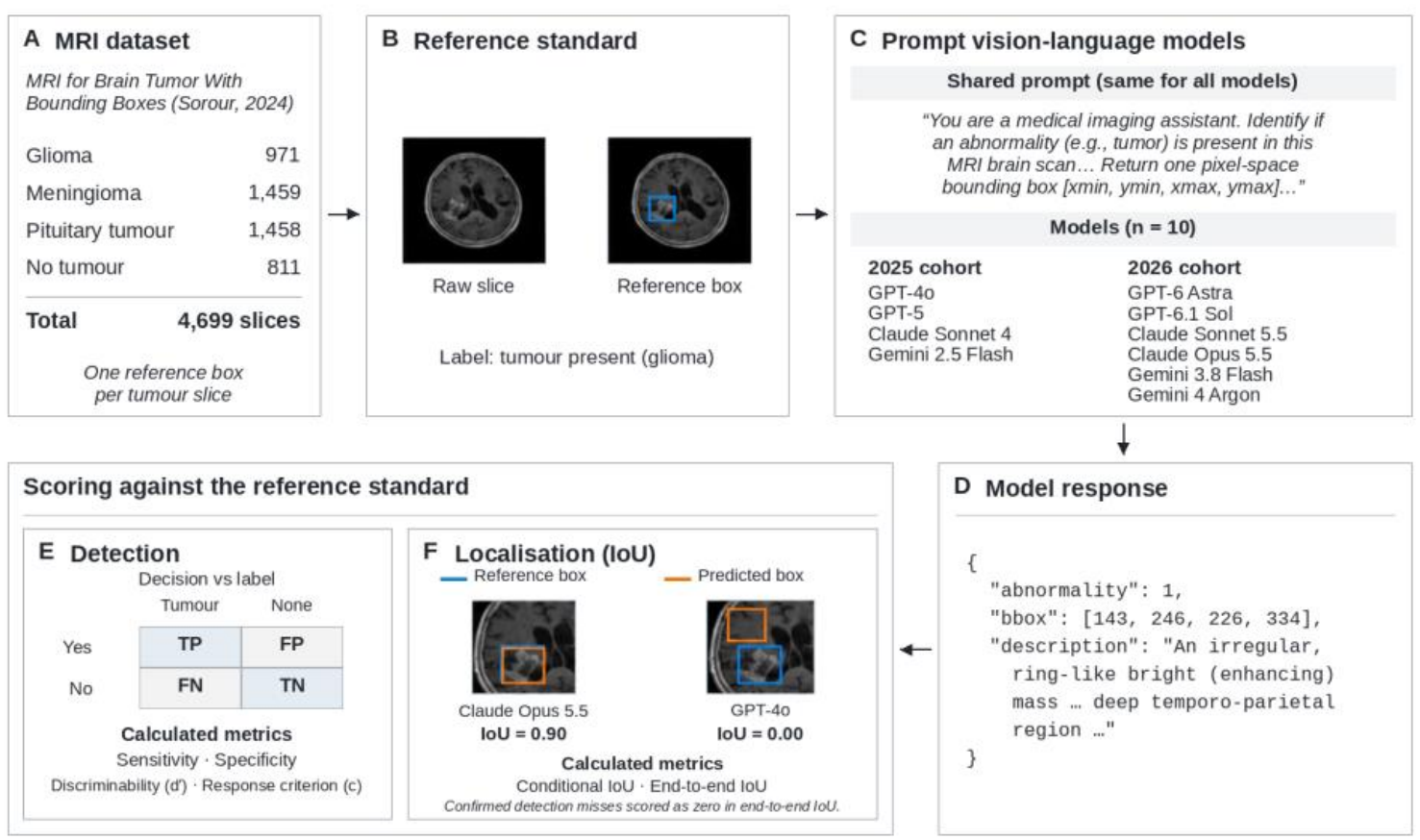
Workflow of images and model evaluations through the detection and localisation analyses. *Note.* Each assessment is one model’s response to one image. Detection analyses excluded unusable binary responses per model. Conditional intersection over union (IoU) required a scorable predicted box.

## Appendix S2: Supplemental Results

### Response Coverage

Of the 46,990 individual model evaluations, 104 (0.22%) yielded unusable binary responses and were excluded from the primary detection analyses (Table S2). Gemini 4 Argon accounted for 52 (50.0%) of these responses, including 29 for no-tumour images. GPT-6 Astra, GPT-6.1 Sol, Claude Sonnet 5.5 and Claude Opus 5.5 returned usable binary responses for all 4,699 images.

### Tumour-Specific Detection

Pituitary tumours had the lowest sensitivity across all ten models (Table S3). In the 2025 cohort, pituitary sensitivity ranged from 19.6% to 88.0%, compared with 90.5%-97.2% among 2026 models. All 2026 models achieved at least 97.5% sensitivity for glioma and 99.5% for meningioma. The 2026 cohort showed a significant model-by-tumour-category interaction (Wald χ²(10) = 103.76; *P* < .001). On matched images, GPT-6.1 Sol exceeded Gemini 3.8 Flash by 6.72 percentage points for pituitary tumours and 1.65 for glioma (both Holm-adjusted P < .001). The difference for meningioma was 0.28 percentage points (Holm-adjusted P = .125).

### Localisation Coverage

Of the 38,880 tumour-positive evaluations, 33,831 (87.0%) returned a positive tumour decision and a scorable bounding box. The proportion of evaluations yielding scorable detections increased from 71.5% among 2025 models to 97.4% among 2026 models. Among scorable detections, the proportion of predicted bounding boxes with no overlap with the reference bounding box decreased from 13.0% to 2.7%.

### Localisation by Model and Tumour Category

Every 2026 model exceeded every 2025 model on mean conditional and end-to-end IoU (Table S4). Across cohorts, mean conditional IoU increased from 0.226 to 0.744, while end-to-end IoU increased from 0.163 to 0.728. The three largest differences between the endpoints occurred for pituitary tumours evaluated by 2025 models. For GPT-4o, conditional pituitary IoU was 0.26, and end-to-end IoU was 0.05 when confirmed detection misses were scored as zero.

Model, tumour category, and their interaction were significant for both IoU endpoints (all *P* < .001; Table S4). Among 2026 models, conditional IoU was highest for meningioma, followed by glioma and pituitary tumours, with all pairwise differences significant after Holm adjustment (*P* < .001).

**Table S2.** Detection When Unusable Binary Responses Were Scored as Incorrect.

| **Model** | **Unusable responses** | **Primary *d*′ (95% CI)** | **Primary rank** | **Sensitivity (%)** | **Specificity (%)** | ***d*′ (95% CI)** | **Rank** |
|---|---|---|---|---|---|---|---|
| **2025 cohort** |  |  |  |  |  |  |  |
| GPT-4o | 11 | 2.51 (2.30, 2.80) | 6 | 59.4 | 98.9 | 2.50 (2.31, 2.79) | 6 |
| GPT-5 | 1 | 1.96 (1.83, 2.10) | 9 | 71.0 | 92.0 | 1.95 (1.83, 2.09) | 8 |
| Claude Sonnet 4 | 4 | 1.76 (1.63, 1.90) | 10 | 61.3 | 92.5 | 1.72 (1.60, 1.86) | 10 |
| Gemini 2.5 Flash | 27 | 1.98 (1.87, 2.09) | 8 | 94.5 | 62.5 | 1.91 (1.81, 2.02) | 9 |
| **2026 cohort** |  |  |  |  |  |  |  |
| GPT-6 Astra | 0 | 2.71 (2.57, 2.86) | 5 | 98.8 | 67.7 | 2.71 (2.58, 2.86) | 4 |
| GPT-6.1 Sol | 0 | 2.76 (2.62, 2.91) | 4 | 98.9 | 67.6 | 2.76 (2.62, 2.91) | 2 |
| Claude Sonnet 5.5 | 0 | 2.47 (2.35, 2.60) | 7 | 97.7 | 68.4 | 2.47 (2.35, 2.59) | 7 |
| Claude Opus 5.5 | 0 | 2.80 (2.68, 2.94) | 2 | 97.6 | 79.5 | 2.80 (2.68, 2.94) | 1 |
| Gemini 3.8 Flash | 9 | 2.76 (2.64, 2.89) | 3 | 95.7 | 84.6 | 2.73 (2.61, 2.86) | 3 |
| Gemini 4 Argon | 52 | 2.88 (2.75, 3.02) | 1 | 95.6 | 83.6 | 2.68 (2.56, 2.81) | 5 |

*Note*. Primary values use each model’s usable responses only. The last four columns score each unusable response as a false negative (tumour-positive image) or false positive (no-tumour image). *d*′ = discriminability. CIs are from 5,000 class-stratified image bootstrap resamples. Ranks are among all 10 models (1 = highest *d*′).

**Table S3.** Sensitivity by Tumour Category.

| **Model** | **Glioma** | **Meningioma** | **Pituitary tumour** |
|---|---|---|---|
| **2025 cohort** |  |  |  |
| GPT-4o | 786/967<br>81.3 (78.7, 83.6) | 1,237/1,454<br>85.1 (83.2, 86.8) | 285/1,456<br>19.6 (17.6, 21.7) |
| GPT-5 | 864/971<br>89.0 (86.9, 90.8) | 1,340/1,458<br>91.9 (90.4, 93.2) | 558/1,458<br>38.3 (35.8, 40.8) |
| Claude Sonnet 4 | 722/971<br>74.4 (71.5, 77.0) | 1,206/1,459<br>82.7 (80.6, 84.5) | 457/1,458<br>31.3 (29.0, 33.8) |
| Gemini 2.5 Flash | 957/968<br>98.9 (98.0, 99.4) | 1,433/1,435<br>99.9 (99.5, 100.0) | 1,283/1,458<br>88.0 (86.2, 89.6) |
| **2026 cohort** |  |  |  |
| GPT-6 Astra | 969/971<br>99.8 (99.3, 99.9) | 1,459/1,459<br>100.0 (99.7, 100.0) | 1,413/1,458<br>96.9 (95.9, 97.7) |
| GPT-6.1 Sol | 971/971<br>100.0 (99.6, 100.0) | 1,459/1,459<br>100.0 (99.7, 100.0) | 1,417/1,458<br>97.2 (96.2, 97.9) |
| Claude Sonnet 5.5 | 964/971<br>99.3 (98.5, 99.7) | 1,452/1,459<br>99.5 (99.0, 99.8) | 1,382/1,458<br>94.8 (93.5, 95.8) |
| Claude Opus 5.5 | 959/971<br>98.8 (97.9, 99.3) | 1,455/1,459<br>99.7 (99.3, 99.9) | 1,382/1,458<br>94.8 (93.5, 95.8) |
| Gemini 3.8 Flash | 955/971<br>98.4 (97.3, 99.0) | 1,447/1,451<br>99.7 (99.3, 99.9) | 1,319/1,458<br>90.5 (88.9, 91.9) |
| Gemini 4 Argon | 945/969<br>97.5 (96.3, 98.3) | 1,446/1,451<br>99.7 (99.2, 99.9) | 1,325/1,445<br>91.7 (90.2, 93.0) |

*Note*. Values are detected tumours/analysed tumour images, with sensitivity as a percentage (Wilson 95% CI) below. Images without a usable binary response are excluded from the denominator.

**Table S4.** Conditional and End-to-End Intersection over Union by Model and Tumour Category.

| **Model** | **Glioma** |  | **Meningioma** |  | **Pituitary** |  | **Overall** |  |
|  | **Conditional** | **End-to-end** | **Conditional** | **End-to-end** | **Conditional** | **End-to-end** | **Conditional** | **End-to-end** |
|---|---|---|---|---|---|---|---|---|
| **2025 cohort** |  |  |  |  |  |  |  |  |
| GPT-4o | 0.157<br>(0.147-0.168) | 0.128<br>(0.119-0.137) | 0.205<br>(0.196-0.215) | 0.175<br>(0.166-0.184) | 0.255<br>(0.229-0.283) | 0.050<br>(0.043-0.058) | 0.206<br>(0.196-0.216) | 0.117<br>(0.113-0.123) |
| GPT-5 | 0.245<br>(0.236-0.254) | 0.218<br>(0.208-0.228) | 0.282<br>(0.274-0.290) | 0.259<br>(0.250-0.267) | 0.240<br>(0.225-0.256) | 0.092<br>(0.084-0.100) | 0.256<br>(0.249-0.262) | 0.190<br>(0.184-0.195) |
| Claude Sonnet 4 | 0.241<br>(0.227-0.256) | 0.179<br>(0.167-0.192) | 0.301<br>(0.289-0.313) | 0.249<br>(0.237-0.261) | 0.217<br>(0.198-0.236) | 0.068<br>(0.060-0.076) | 0.253<br>(0.245-0.262) | 0.165<br>(0.159-0.172) |
| Gemini 2.5 Flash | 0.172<br>(0.163-0.181) | 0.170<br>(0.162-0.179) | 0.222<br>(0.214-0.230) | 0.221<br>(0.213-0.229) | 0.171<br>(0.161-0.182) | 0.151<br>(0.142-0.160) | 0.188<br>(0.183-0.194) | 0.181<br>(0.176-0.186) |
| **2026 cohort** |  |  |  |  |  |  |  |  |
| GPT-6 Astra | 0.751<br>(0.738-0.764) | 0.749<br>(0.735-0.762) | 0.878<br>(0.873-0.884) | 0.878<br>(0.873-0.884) | 0.707<br>(0.694-0.720) | 0.685<br>(0.671-0.699) | 0.779<br>(0.773-0.785) | 0.771<br>(0.764-0.778) |
| GPT-6.1 Sol | 0.752<br>(0.739-0.765) | 0.752<br>(0.738-0.764) | 0.879<br>(0.874-0.884) | 0.879<br>(0.874-0.884) | 0.702<br>(0.689-0.715) | 0.683<br>(0.669-0.696) | 0.778<br>(0.771-0.784) | 0.771<br>(0.765-0.777) |
| Claude Sonnet 5.5 | 0.760<br>(0.745-0.774) | 0.754<br>(0.739-0.769) | 0.861<br>(0.855-0.867) | 0.857<br>(0.851-0.863) | 0.712<br>(0.698-0.726) | 0.675<br>(0.659-0.691) | 0.778<br>(0.771-0.785) | 0.762<br>(0.754-0.770) |
| Claude Opus 5.5 | 0.728<br>(0.712-0.743) | 0.719<br>(0.702-0.735) | 0.830<br>(0.821-0.839) | 0.828<br>(0.818-0.837) | 0.674<br>(0.660-0.689) | 0.639<br>(0.623-0.655) | 0.744<br>(0.736-0.752) | 0.729<br>(0.720-0.737) |
| Gemini 3.8 Flash | 0.602<br>(0.580-0.623) | 0.592<br>(0.568-0.614) | 0.684<br>(0.667-0.702) | 0.683<br>(0.665-0.701) | 0.549<br>(0.529-0.568) | 0.496<br>(0.477-0.516) | 0.611<br>(0.600-0.623) | 0.590<br>(0.579-0.602) |
| Gemini 4 Argon | 0.742<br>(0.728-0.757) | 0.724<br>(0.708-0.739) | 0.844<br>(0.837-0.851) | 0.841<br>(0.834-0.848) | 0.737<br>(0.726-0.748) | 0.676<br>(0.661-0.690) | 0.774<br>(0.768-0.781) | 0.747<br>(0.739-0.754) |

*Note.* Values are mean intersection over union (IoU) with 95% bootstrap confidence intervals. Conditional IoU includes correct detections with scorable bounding boxes. End-to-end IoU additionally scores confirmed detection misses as zero. Unusable binary responses and positive detections with unscorable boxes are excluded from both analyses. For each model, overall IoU is the average of the three tumour-category means.

## Contributions

**EB:** conceptualisation, data curation, formal analysis, funding acquisition, investigation, methodology, visualisation, writing —original draft.

**KS:** conceptualisation, methodology, supervision, writing—review & editing.

## Data Availability

The brain MRI images and corresponding reference bounding-box annotations used in this study are publicly available through the Open Science Framework (https://osf.io/ar4g8/). The original dataset was obtained from Kaggle (https://www.kaggle.com/datasets/ahmedsorour1/mri-for-brain-tumor-with-bounding-boxes). Model-generated responses, processed data and statistical analysis scripts are available from the corresponding author upon reasonable request.

https://osf.io/ar4g8/

## Acknowledgements

We would like to thank Gene Tang for technical assistance and Reece Roberts for discussions. EB was partially supported by a Ngā Motu Whakahī Postgraduate Research Output Award from the University of Auckland. KS was partially supported by a Marsden Fast Start Grant from the Royal Society of New Zealand (MFP-UOA2109).

Generative AI tools, including ChatGPT (OpenAI) and Claude (Anthropic), were used to assist with part of the development, refinement and debugging of Python code for data processing, statistical analysis and visualisation. These tools also assisted with literature searches, manuscript organisation and proofreading. The authors reviewed all AI-assisted contributions and take full responsibility for the scientific content of the manuscript.

## References

1. Anthropic. (n.d.). Thinking. Claude Platform Docs. Retrieved December 4, 2026, from https://platform.claude.com/docs/en/build-with-claude/thinking#sampling-parameters

2. Buckley, T. A., Diao, J. A., Srivastava, C. N., Brodeur, P. G., Rajpurkar, P., Rodman, A., & Manrai, A. K. (2026). Multimodal foundation models exploit text to make medical image predictions. Nature Communications, 17(1), 7475. 10.1038/s41467-026-74207-5

3. Chen, L., Zaharia, M., & Zou, J. (2024). How is ChatGPT’s behavior changing over time? Harvard Data Science Review, 6(2). 10.1162/99608f92.5317da47

4. Farhat, M., Fuller, G. N., Wintermark, M., Chung, C., Kumar, V. A., & Chen, M. (2023). Multifocal and multicentric glioblastoma: Imaging signature, molecular characterization, patterns of spread, and treatment. The Neuroradiology Journal, 19714009231193162. 10.1177/19714009231193162

5. Gosai, A., Kavishwar, A., McNamara, S. L., Samineni, S., Umeton, R., Chowdhury, A., & Lotter, W. (2026). Beyond diagnosis: Evaluating multimodal LLMs for pathology localization in chest radiographs. Proceedings of Machine Learning Research, 297, 572–587. https://proceedings.mlr.press/v297/gosai26a.html

6. Hautus, M. J. (1995). Corrections for extreme proportions and their biasing effects on estimated values of d′. Behavior Research Methods, Instruments, & Computers, 27(1), 46–51. 10.3758/BF03203619

7. Holm, S. (1979). A simple sequentially rejective multiple test procedure. Scandinavian Journal of Statistics, 6(2), 65–70. https://www.jstor.org/stable/4615733

8. Li, Y., Liu, Y., Wang, Z., Liang, X., Wang, L., Liu, L., Cui, L., Tu, Z., Wang, L., & Zhou, L. (2024). A systematic evaluation of GPT-4V’s multimodal capability for medical image analysis. arXiv. 10.48550/arXiv.2310.20381

9. Macmillan, N. A., & Creelman, C. D. (2005). Detection theory: A user’s guide (2nd ed.). Lawrence Erlbaum Associates.

10. Maier-Hein, L., Reinke, A., Godau, P., Tizabi, M. D., Buettner, F., Christodoulou, E., Glocker, B., Isensee, F., Kleesiek, J., Kozubek, M., Reyes, M., Riegler, M. A., Wiesenfarth, M., Kavur, A. E., Sudre, C. H., Baumgartner, M., Eisenmann, M., Heckmann-Nötzel, D., Rädsch, T., … Jäger, P. F. (2024). Metrics reloaded: recommendations for image analysis validation. Nature Methods, 21(2), 195–212. 10.1038/s41592-023-02151-z

11. McNemar, Q. (1947). Note on the sampling error of the difference between correlated proportions or percentages. Psychometrika, 12(2), 153–157. 10.1007/BF02295996

12. Meddeb, A., Rangus, I., Pagano, P., Dkhil, I., Jelassi, S., Bressem, K., Scheel, M., Wattjes, M. P., Nagi, S., Pierot, L., & Soize, S. (2025). Evaluating the diagnostic accuracy of vision language models for neuroradiological image interpretation. Npj Digital Medicine, 8(1), 666. 10.1038/s41746-025-02047-6

13. Moëll, B., & Sand Aronsson, F. (2025). Harm reduction strategies for thoughtful use of large language models in the medical domain: Perspectives for patients and clinicians. Journal of Medical Internet Research, 27, e75849. 10.2196/75849

14. Morris, Z., Whiteley, W. N., Longstreth, W. T., Weber, F., Lee, Y., Tsushima, Y., Alphs, H., Ladd, S. C., Warlow, C., Wardlaw, J. M., & Salman, R. A. (2009). Incidental findings on brain magnetic resonance imaging: systematic review and meta-analysis. BMJ, 339, b3016. 10.1136/bmj.b3016

15. Musthafa, N., Masud, M. M., Memon, Q., & Farhad, M. (2025). VISION: View-specific integrated segmentation-classification framework for accurate brain tumor detection in MRI scans. PLoS ONE, 20(10), e0332395. 10.1371/journal.pone.0332395

16. Naeem, F., Haroon, A., Minallah, N., Ahmad, T., & Dost, S. (2026). Comparative evaluation of convolutional and transformer-based object detection models for brain tumor localization in MRI. PLoS ONE, 21(9), e0358483. 10.1371/journal.pone.0358483

17. National Institute for Health and Care Excellence. (2018). Brain tumours (primary) and brain metastases in over 16s (NICE Guideline No. NG99). https://www.nice.org.uk/guidance/ng99

18. OpenAI. (n.d.). Using GPT-6. OpenAI API. Retrieved December 4, 2026, from https://developers.openai.com/api/docs/guides/latest-model?model=gpt-6-astra

19. Reinke, A., Tizabi, M. D., Baumgartner, M., Eisenmann, M., Heckmann-Nötzel, D., Kavur, A. E., Rädsch, T., Sudre, C. H., Acion, L., Antonelli, M., Arbel, T., Bakas, S., Benis, A., Buettner, F., Cardoso, M. J., Cheplygina, V., Chen, J., Christodoulou, E., Cimini, B. A., … Maier-Hein, L. (2024). Understanding metric-related pitfalls in image analysis validation. Nature Methods, 21(2), 182–194. 10.1038/s41592-023-02150-0

20. Rezatofighi, H., Tsoi, N., Gwak, J., Sadeghian, A., Reid, I., & Savarese, S. (2019). Generalized intersection over union: A metric and a loss for bounding box regression. In Proceedings of the IEEE/CVF Conference on Computer Vision and Pattern Recognition (pp. 658–666). 10.1109/CVPR.2019.00075

21. Schramm, S., Preis, S., Metz, M., Jung, K., Schmitz-Koep, B., Zimmer, C., Wiestler, B., Hedderich, D. M., & Kim, S. H. (2025). Impact of multimodal prompt elements on diagnostic performance of GPT-4V in challenging brain MRI cases. Radiology, 314(1), e240689. 10.1148/radiol.240689

22. Song, J., Jeong, W. G., Ko, H., Hwang, E. J., & Lee, T. (2026). Do accuracy gains reflect genuine visual understanding? A Multi-Model Evaluation of Vision–Language models in thoracic imaging. Journal of Imaging Informatics in Medicine. 10.1007/s10278-026-02217-2

23. Sorour, A. (2024). MRI for brain tumor with bounding boxes [Data set]. Open Science Framework. https://osf.io/ar4g8/

24. Swinburne, N. C., Yadav, V., Kim, J., Choi, Y. R., Gutman, D. C., Yang, J. T., Moss, N., Stone, J., Tisnado, J., Hatzoglou, V., Haque, S. S., Karimi, S., Lyo, J., Juluru, K., Pichotta, K., Gao, J., Shah, S. P., Holodny, A. I., Young, R. J., & Rangavajhala, S. N. (2022). Semisupervised training of a brain MRI tumor detection model using mined annotations. Radiology, 303(1), 80–89. 10.1148/radiol.210817

25. Ultralytics. (2026, November 15). Object detection datasets for YOLO. Ultralytics Docs. https://docs.ultralytics.com/datasets/detect#ultralytics-yolo-format

26. Wilson, E. B. (1927). Probable inference, the law of succession, and statistical inference. Journal of the American Statistical Association, 22(158), 209–212. 10.1080/01621459.1927.10502953

27. Xu, B. C., Wu, L., & Ryu, A. (2026). Measuring pretraining contamination in Public Medical Vision-Language benchmarks. arXiv. 10.48550/arxiv.2606.10066

